# Marking computed tomography-Guided Burr-Hole Surgery with Middle Meningeal Artery Coagulation and Severance for Chronic Subdural Hematoma: A Technical Note

**DOI:** 10.64898/2026.12.04.26369668

**Authors:** Seigo Kimura, Kenichiro Eza, Munehiro Otsuka, Ryokichi Yagi, Norihito Fukawa, Daiji Ogawa, Hirokatsu Taniguchi, Masahiko Wanibuchi

## Abstract

**Background:** Accurate identification of the middle meningeal artery (MMA) is critical for direct MMA coagulation and severance during burr-hole surgery for chronic subdural hematoma. Marking computed tomography (CT)-guided burr-hole surgery incorporating MMA coagulation and severance (M-MACS) was developed, and its targeting precision and technical modifications were assessed.

Technique: A total of 22 consecutive patients with 26 hematomas treated between March and August 2026 were retrospectively analyzed. The MMA course was delineated by identifying its osseous groove using three-dimensional CT reconstruction. An additional CT scan incorporating a scalp surface marker (marking CT) was performed to detect positional discrepancies and refine the predetermined burr-hole location before surgery. The designated MMA branch was successfully targeted in 19 hematomas (73.1%), an adjacent branch in 6 (23.1%), and no branch in 1 (3.8%), resulting in an overall MMA capture rate of 96.2%. The mean marking error, target adjustment, and burr-hole placement error were 8.3 ± 4.9 mm, 6.1 ± 4.1 mm, and 5.6 ± 4.0 mm, respectively. Progressive technical modifications comprised two-dimensional evaluations, reduction of the skin incision, and direct cranial-surface marking. Precise targeting was achieved in nine consecutive hematomas, from the 17th through the 25th hematoma. No perioperative adverse events were documented, and the 3-month recurrence-free rate was 92.3% per hematoma.

**Conclusions:** M-MACS enabled individualized MMA localization and precise burr-hole positioning without requiring dedicated intraoperative guidance equipment. Further investigations employing a standardized procedural protocol are warranted to determine its reproducibility and clinical effectiveness.

## 1. Introduction

Recent investigations have established the efficacy of middle meningeal artery (MMA) embolization in the management of chronic subdural hematoma (CSDH) (1,2). Alternatively, direct coagulation and severance of the MMA through a burr hole have been advocated as an adjunctive technique to conventional hematoma evacuation (3–6). Precise localization of the MMA is fundamental to the successful execution of this procedure. Although cerebral angiography, intraoperative fluoroscopy, and neuronavigation have been employed for MMA localization (3–5), these modalities necessitate additional invasive procedures or dedicated guidance systems. Dowaki et al. (6) delineated the MMA trajectory based on its osseous groove using three-dimensional (3D) reconstruction of preoperative computed tomography (CT) images. However, transferring the imaging-derived target coordinates onto the scalp remains technically challenging.

To overcome this limitation, marking CT-guided burr-hole surgery incorporating MMA coagulation and severance (M-MACS) was developed. An additional CT scan performed with a scalp surface marker enables the spatial correspondence between the marker and the MMA groove to be assessed, thereby facilitating adjustment of the planned burr-hole location before surgery. This technical note delineates the surgical technique, targeting accuracy, and stepwise technical refinements of M-MACS.

## 2. Technical Note

### 2.1. Patient Selection and Clinical Characteristics

This retrospective investigation received approval from the institutional ethics committee (approval No. 2418; April 27, 2026). Informed consent for treatment and the potential use of anonymized clinical information for research purposes was obtained from the patients. A total of 22 consecutive patients with 26 hematomas who underwent M-MACS at our institution between March and August 2026 were retrospectively analyzed. During this period, M-MACS was adopted as the standard surgical approach for patients with symptomatic CSDH requiring burr-hole drainage, without predefined exclusion criteria. Although most procedures were conducted by the first author, all preoperative image reconstructions and burr-hole localization plans were prepared by the first author, who participated in every procedure as the lead surgeon or an assistant and guided burr-hole positioning. Patient and hematoma characteristics comprised age, sex, antiplatelet or anticoagulant therapy, hematoma laterality, internal architecture, maximum hematoma thickness, and midline displacement.

Hematoma architecture was categorized as homogeneous, laminar, separated, or trabecular based on preoperative CT findings. Midline displacement was evaluated exclusively in patients with unilateral CSDH.

### 2.2. Image Reconstruction and Surgical Procedure

#### Step 1: Preliminary target localization and scalp marking

At our institution, noncontrast head CT examinations were routinely acquired using a slice thickness of 0.625 mm and reformatted into 5-mm-thick images for standard diagnostic assessment. Upon CSDH identification, the original thin-section datasets were transferred to SYNAPSE VINCENT version 6.8.0377 (FUJIFILM, Tokyo, Japan) for 3D skull reconstruction. The MMA trajectory was delineated based on its osseous groove along the inner cranial surface, and the anterior MMA branch was primarily delineated as the target. A virtual yellow cylinder measuring 10 mm in diameter and 20 mm in length was positioned at the anticipated burr-hole location, traversing the skull (Fig. 1A).

**Figure 1.**
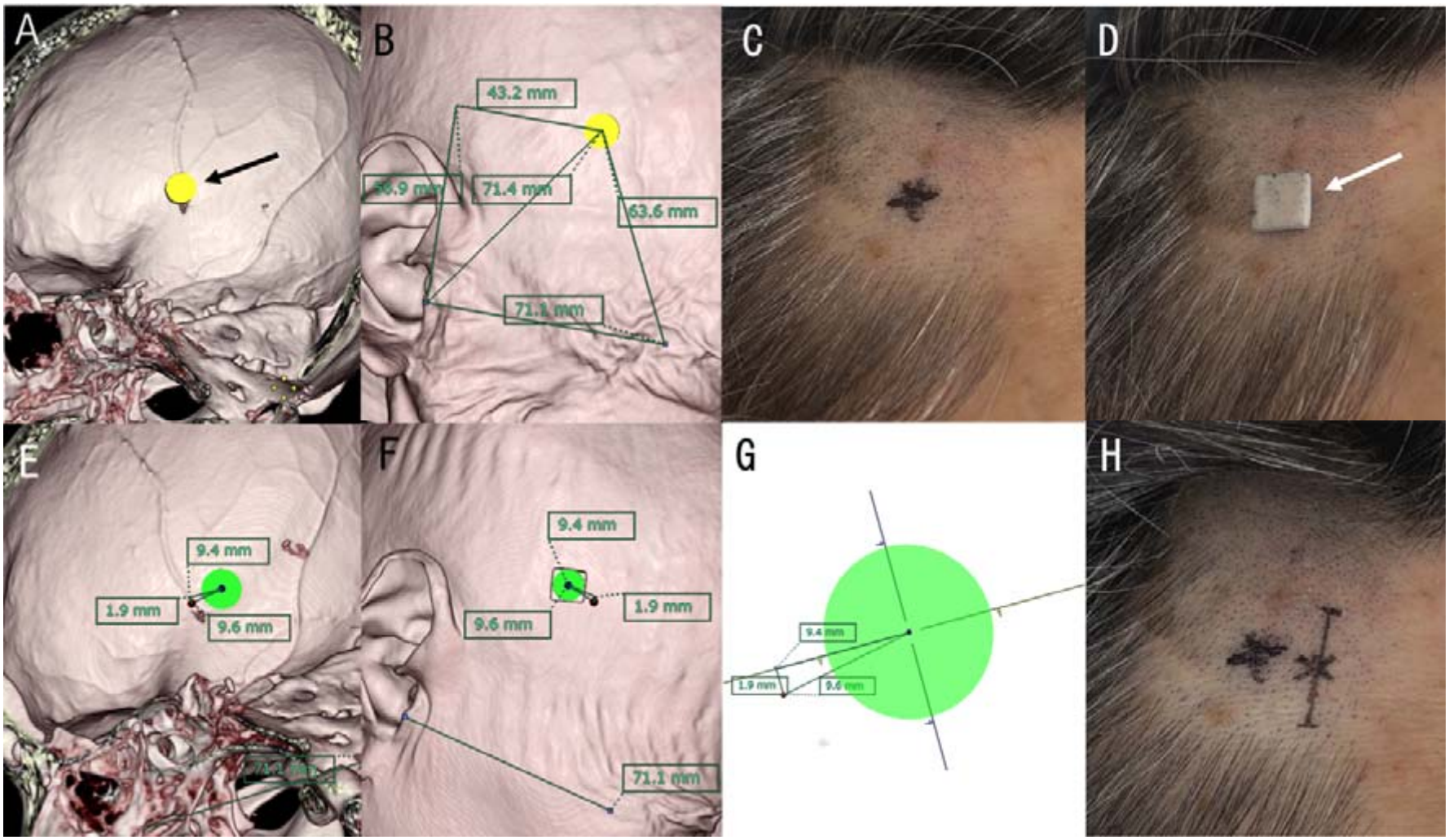
Preoperative planning and marking procedure for marking computed tomography-guided burr-hole surgery incorporating middle meningeal artery coagulation and severance. (A) A yellow cylinder (black arrow) measuring 10 mm in diameter and 20 mm in length was positioned at the planned burr-hole site, extending through the skull. Its center indicated the intended marking position (planned marking). (B) Linear distances between the lateral canthus, tragus, and cylinder, as well as the perpendicular and parallel distances from the lateral canthus–tragus line to the cylinder, were measured. (C) A "×" was placed on the scalp at the corresponding location. (D) A 1 × 1-cm piece of eraser (white arrow) was positioned over the center of the mark as a surface marker. (E–G) Marking computed tomography images were reconstructed with SYNAPSE VINCENT, and a green cylinder was positioned at the surface marker site. The center of the green cylinder (blue point) indicated the actual marking position (actual marking), whereas the intended middle meningeal artery target (red point) indicated the final target. The distance between these points was quantified: (E) inner skull surface view; (F) skin surface view; and (G) measurement on two-dimensional images. (H) Based on these measurements, the final burr-hole site (final target) was determined, and a longitudinal skin incision centered over this site was delineated on the scalp. Panels (A), (B), and (E–G) depict images from the same patient, whereas panels (C), (D), and (H) depict images from another patient.

The line connecting the ipsilateral lateral canthus and tragus (lateral canthus–tragus line) was used as a reference for linear measurements, including perpendicular and parallel distances (Fig. 1B). Based on these measurements, an "×" was placed at the corresponding scalp location (Fig. 1C), and a 1 × 1-cm piece of eraser was positioned centrally over the mark as a surface marker (Fig. 1D). The eraser was secured with an elastic net to minimize displacement during CT acquisition.

#### Step 2: Marking CT and target adjustment

An additional noncontrast head CT examination with a slice thickness of 0.625 mm was performed while the scalp surface marker remained in position (marking CT) to identify discrepancies between the actual scalp marking and the imaging-derived MMA target. The marking CT datasets were reconstructed using SYNAPSE VINCENT. A virtual green cylinder was positioned at the surface marker. The spatial correspondence between the actual marking location (blue point) and intended MMA target (red point) was assessed (Figs. 1E–G). Based on the direction and distance between these points, the definitive burr-hole location was established on the scalp, and a longitudinal skin incision was marked accordingly (Fig. 1H).

#### Step 3: Burr-hole surgery and MMA coagulation and severance

For unilateral cases, the patient was placed in the supine position with a shoulder roll under the ipsilateral shoulder. The head was rotated toward the contralateral side and stabilized using a horseshoe headrest. Under local anesthetic infiltration, the skin and underlying temporal muscle were incised along the preoperatively designated incision line, and the skull was exposed using a Jansen retractor.

An 11.5-mm burr hole was fashioned using a trephine. The residual bone was thinned using a smaller trephine and removed with a curette to expose the underlying dura and MMA. The presence of an MMA branch within the burr hole was confirmed by direct inspection (Fig. 2A), and the vessel was coagulated using bipolar forceps before being transected during dural opening.

**Figure 2.**
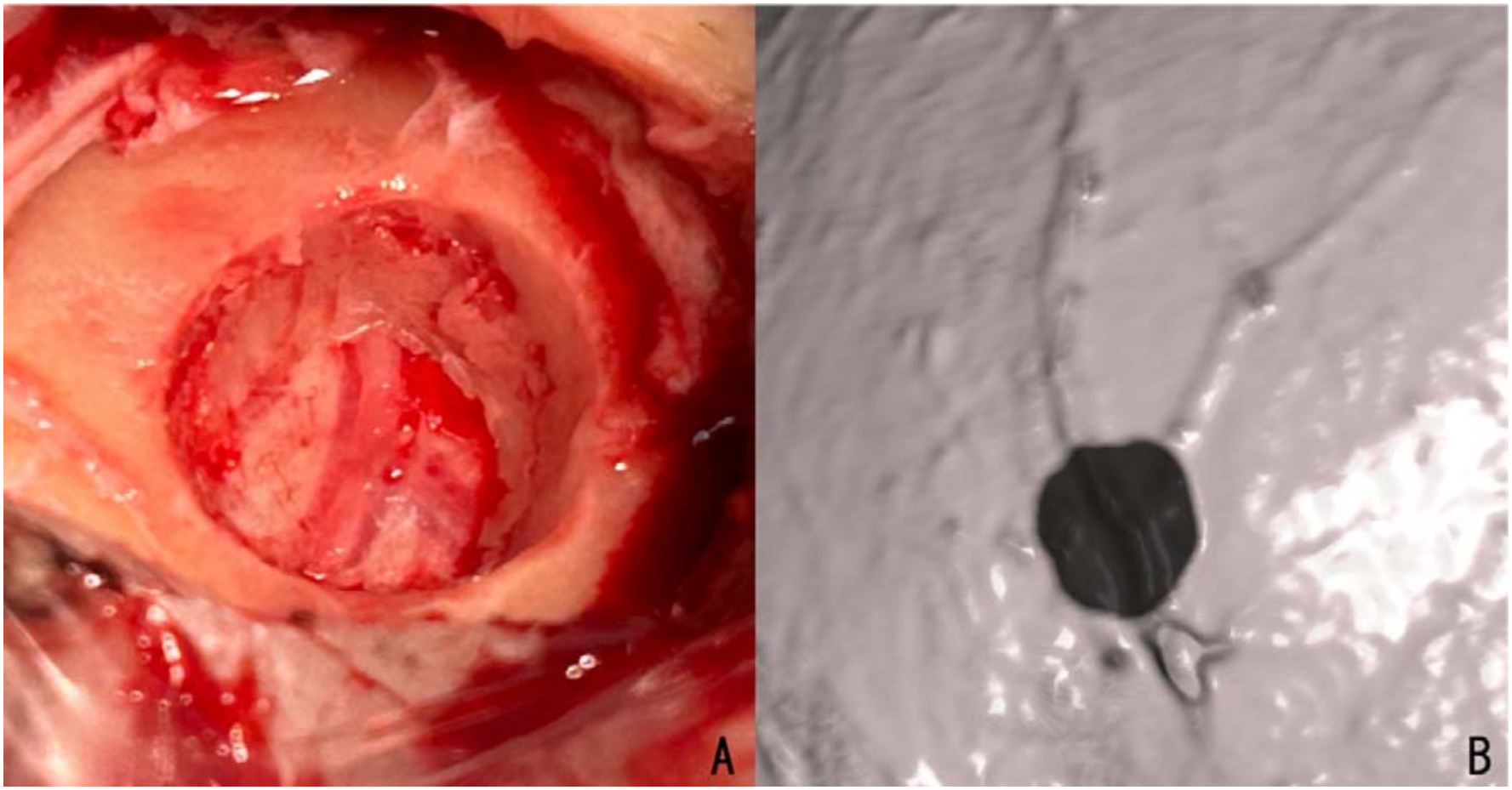
Intraoperative visualization of the middle meningeal artery (MMA) and postoperative evaluation of burr-hole positioning. (A) Following burr-hole creation using a trephine, the MMA within the burr hole was verified by direct intraoperative visualization. (B) Preoperative and postoperative thin-slice computed tomography images were reconstructed and co-registered using SYNAPSE VINCENT to visualize the spatial relationship between the burr hole and the osseous groove of the MMA. The center of the burr hole on the fused image was designated as the burr-hole center.

The dura was incised in a cruciate fashion, and the dural edges were coagulated and retracted. The outer hematoma membrane was incised, followed by hematoma evacuation and irrigation with normal saline. A subdural drainage catheter (SILASCON, model 785-5N, inner diameter 2.1 mm, outer diameter 3.5 mm; Kaneka Corporation, Japan) was placed within the hematoma cavity and connected to a closed drainage system, followed by wound closure.

The drainage catheter was routinely withdrawn on postoperative Day 1 following follow-up cranial CT imaging. To reduce the risk of excessive drainage, the catheter was clamped once the cumulative drainage volume reached 200 mL.

Goreisan, a traditional Japanese Kampo formulation evaluated for its potential role in preventing CSDH recurrence (7,8), was administered orally at 7.5 g/day in three divided doses, beginning on postoperative Day 1 and continuing through the 3-month radiological follow-up.

### 2.3. Technical Evolution and Refinements

M-MACS was progressively modified during the study period to improve surgical exposure and targeting accuracy, as described below.

#### Refinement 1: Target selection and patient positioning

In the initial bilateral case involving the fourth and fifth hematomas, inferiorly located MMA targets limited surgical exposure because of the thickness of the temporal muscle, and one burr hole was positioned near the hematoma margin. Accordingly, beginning with the sixth hematoma, the anterior MMA branch was preferentially selected at a location inferior to the temporal line but sufficiently distant from the skull base, considering both the MMA course and hematoma extent. In the initial bilateral case, both sides were operated on with the head in a neutral position. In subsequent bilateral cases, each side was treated sequentially using a shoulder roll and contralateral head rotation, as in unilateral procedures.

#### Refinement 2: Supplementary two-dimensional image evaluation

Initially, the definitive burr-hole location was established exclusively using 3D-reconstructed images. Beginning with the 12th hematoma, axial, coronal, and sagittal 2D images were incorporated into the marking CT assessment to better visualize the spatial correspondence between the MMA groove and scalp marker. Additional perpendicular and parallel measurements relative to the lateral canthus–tragus line were obtained (Fig. 1G).

#### Refinement 3: Minimization of skin incision length

Initially, the skin incision measured approximately 3 cm without a standardized length. Beginning with the 16th hematoma, the incision length was standardized at 2.5 cm to minimize surgical exposure.

#### Refinement 4: Direct cranial-surface marking

Beginning with the 22nd hematoma, direct cranial-surface marking was introduced to improve target transfer from the scalp to the skull. After surgical exposure, the cranial-surface point directly beneath the midpoint of the skin incision, perpendicular to the skin surface, was marked using a surgical marking pen. The burr hole was then created with the trephine centered over this mark.

### 2.4. Assessment of Targeting Accuracy Postoperative radiological assessment

Postoperative thin-slice CT datasets were reconstructed using SYNAPSE VINCENT and co-registered with preoperative CT images to evaluate the spatial correspondence between the actual burr hole and the osseous groove of the MMA (Fig. 2B). The MMA branch visualized intraoperatively was compared with the branch designated during preoperative planning. All postoperative image reconstructions, image co-registration, procedures, and targeting classifications were conducted by the first author.

#### Quantitative evaluation of positional deviations

To quantify target transfer accuracy from preoperative imaging to the scalp and subsequently to the cranial surface, three distances were measured using SYNAPSE VINCENT:

1. Marking error: the distance between the initially planned marking location (center of the yellow cylinder) and the actual scalp marking location (center of the green cylinder, corresponding to the blue point).
2. Target adjustment: the distance between the actual scalp marking location (blue point) and the definitive planned burr-hole location established using marking CT (final target; red point).
3. Burr-hole placement error: the distance between the final target (red point) and the center of the actual burr hole delineated on fused preoperative and postoperative CT datasets (Fig. 2B).

Vertical and horizontal components were quantified relative to the lateral canthus–tragus line. Superior and inferior shifts were assigned positive and negative vertical values, respectively, while anterior and posterior shifts were assigned positive and negative horizontal values, respectively. Target adjustment represented the positional modification following marking CT and did not necessarily indicate correction of the initial marking error, as the definitive target could differ from the initially planned location.

#### Classification of MMA targeting outcomes

MMA targeting outcomes were categorized into three groups according to intraoperative observations and postoperative radiological assessment:

- Exact hit: The designated MMA branch was contained within the burr hole.
- Adjacent branch hit: An MMA branch other than the designated branch, or a distal branch continuous with the designated branch through a bifurcation, was encompassed within the burr hole.
- Miss: No MMA branch was visualized within the burr hole.

Successful MMA capture was defined as an exact hit or an adjacent branch hit. These classifications represented anatomical targeting accuracy rather than angiographically verified vascular occlusion or clinical efficacy.

### 2.5. Clinical Follow-up

All patients underwent clinical and radiological surveillance for 3 months following surgery. Cranial CT examinations were routinely performed at 1 week and 1 and 3 months postoperatively to evaluate hematoma evolution and identify recurrence; additional examinations were performed at 2 months in selected patients. Three-month follow-up was completed in all patients. Recurrence was defined as symptomatic hematoma re-expansion necessitating repeat surgical evacuation. Transient radiological enlargement that subsequently resolved spontaneously without further surgical intervention was not classified as recurrence. Perioperative adverse events, hematoma recurrence, and subsequent surgical interventions were documented and analyzed descriptively, independently of MMA targeting outcomes.

### 2.6. Statistical Analyses

Statistical analyses were conducted using EZR version 1.70 (Saitama Medical Center, Jichi Medical University, Saitama, Japan) (9). Continuous variables were reported as mean ± standard deviation or median [interquartile range], as appropriate, whereas categorical variables were presented as frequencies and percentages. MMA targeting outcomes and positional deviations were analyzed at the hematoma level. Exact-hit proportions before (*n* = 11) and after (*n* = 15) implementation of 2D assessment were compared using Fisher’s exact test. One-sample *t*-tests against 0 mm were conducted to assess systematic directional deviations in the vertical and horizontal components of marking error, target adjustment, and burr-hole placement error in the entire cohort and subgroups stratified by 2D assessment. All tests were two-tailed, with p-values less than 0.05 considered statistically significant. Given the limited sample size and sequential implementation of technical modifications, statistical comparisons were considered exploratory, and clinical endpoints were summarized descriptively. Burr-hole placement error before and after implementation of direct skull-surface marking were also examined descriptively.

### 2.7. Use of AI-Assisted Tools

ChatGPT (OpenAI) was utilized to support English language refinement, manuscript structuring, numerical computations, and graphical representation of the data. All AI-assisted outputs were critically reviewed and independently verified by the authors, who assume full responsibility for the accuracy and integrity of the manuscript.

### 2.8. Targeting Accuracy and Clinical Outcomes Patient and Hematoma Characteristics

The study cohort comprised 22 patients with 26 hematomas. The population included 13 men (59.1%) and 9 women (40.9%), with a mean age of 81.0 ± 10.2 years. Four patients (18.2%) were receiving antiplatelet treatment, including one patient receiving dual antiplatelet therapy. None of the patients was receiving anticoagulant treatment. Unilateral CSDH was identified in 18 patients (81.8%), whereas bilateral CSDH was identified in 4 (18.2%). Hematoma architecture was categorized as homogeneous in 5 hematomas (19.2%), laminar in 5 (19.2%), separated in 7 (26.9%), and trabecular in 9 (34.6%). The mean maximum hematoma thickness was 20.0 ± 5.7 mm, whereas the mean midline displacement among patients with unilateral CSDH was 8.4 ± 3.7 mm.

#### MMA Targeting and Procedural Outcomes

Among the 26 hematomas, exact hits were documented in 19 (73.1%), adjacent branch hits in 6 (23.1%), and a miss in 1 (3.8%). Accordingly, successful MMA capture was achieved in 25 of 26 hematomas (96.2%). The MMA was directly identified, coagulated using bipolar forceps, and subsequently transected in all 25 hematomas with successful MMA capture. Hematoma evacuation was accomplished in all 26 hematomas without the need for additional or enlarged burr holes.

#### Quantitative Assessment of Positional Deviations

The quantitative measurements and spatial distributions of positional deviations are summarized in Table 1 and Figure 3, respectively. The mean marking error was 8.3 ± 4.9 mm. The corresponding vertical and horizontal components were 0.6 ± 4.0 mm (*P* = 0.44) and −3.5 ± 8.0 mm (*P* = 0.03), respectively, demonstrating posterior displacement of the initial scalp marking. The mean target adjustment was 6.1 ± 4.1 mm, with a horizontal component of 4.6 ± 5.0 mm (*P* <0.001), demonstrating an anterior shift following marking CT. The mean burr-hole placement error was 5.6 ± 4.0 mm. The corresponding vertical and horizontal components were 1.9 ± 5.1 mm (*P* = 0.09) and 1.0 ± 4.0 mm (*P* = 0.23), respectively. Neither component demonstrated a statistically significant directional deviation.

**Figure 3.**
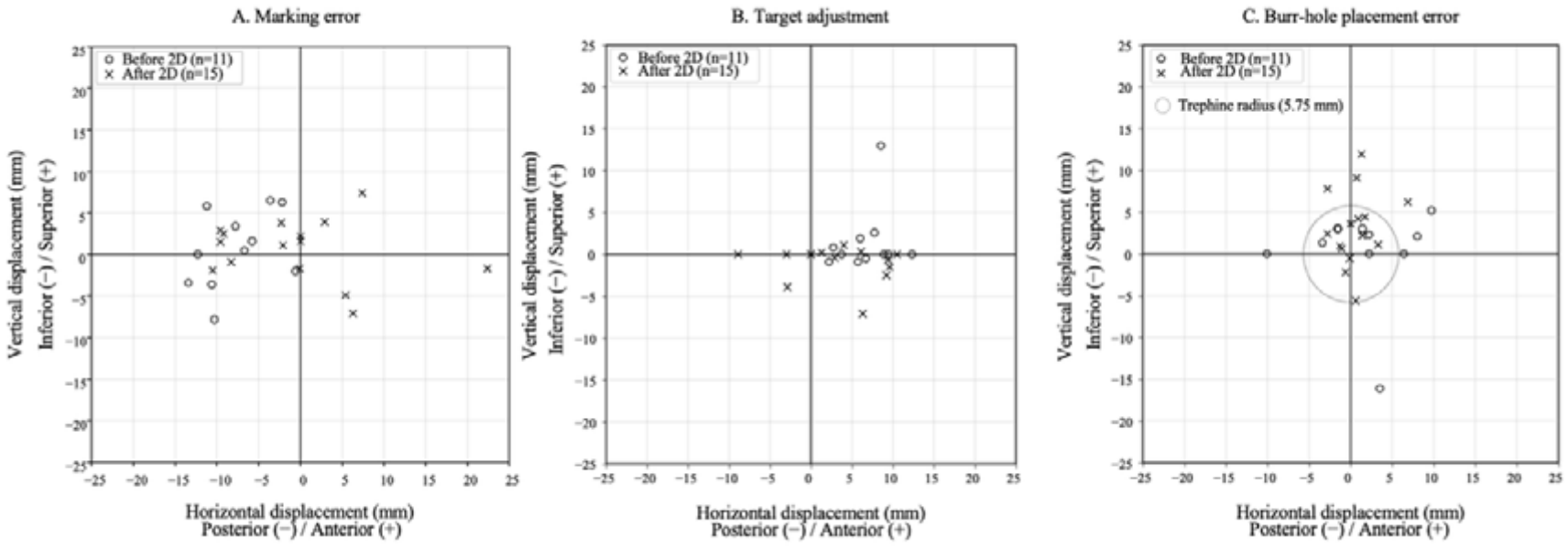
Distribution of positional deviations during marking computed tomography-guided burr-hole surgery incorporating middle meningeal artery coagulation and severance. (A) marking error, (B) target adjustment following marking computed tomography, and (C) burr-hole placement error. Positive horizontal and vertical values indicate anterior and superior displacement, respectively. Open circles denote hematomas treated before the implementation of two-dimensional assessment (*n* = 11), and crosses denote those treated subsequently (*n* = 15). The dashed circle in panel C represents the trephine radius (5.75 mm).

**Table 1.** Quantitative evaluation of middle meningeal artery targeting accuracy Values are presented as mean ± standard deviation. *P* values for the vertical and horizontal components were calculated using one-sample *t*-tests against 0 mm. Positive vertical values indicate superior displacement, whereas negative values indicate inferior displacement. Positive horizontal values indicate anterior displacement, whereas negative values indicate posterior displacement. MMA, middle meningeal artery; 2D, two-dimensional.

| Measurement | All cases (n=26) | Before 2D evaluation(n=11) | After 2D evaluation(n=15) |
|---|---|---|---|
| Marking error |  |  |  |
| distance, mm | 8.3±4.9 | 9.2±3.8 | 7.8±5.5 |
| vertical component, mm | 0.6±4.0 (p=0.44) | 0.7±4.6 (p=0.60) | 0.6±3.7 (p=0.55) |
| horizontal component, mm | -3.5±8.0 (p=0.03) | -7.7±4.3 (p=0.0001) | -0.5±8.8 (p=0.83) |
| Target adjustment |  |  |  |
| distance, mm | 6.1±4.1 | 7.5±4.0 | 5.3±4.0 |
| vertical component, mm | 0.1±3.2 (p=0.92) | 1.5±4.0 (p=0.09) | -1.0±2.1 (p=0.10) |
| horizontal component, mm | 4.6±5.0 (p<0.001) | 6.7±3.1 (p<0.001) | 3.0±5.6 (p=0.06) |
| Burr-hole placement error |  |  |  |
| distance, mm | 5.6±4.0 | 6.6±4.6 | 4.9±3.4 |
| vertical component, mm | 1.9±5.1 (p=0.09) | 0.3±5.7 (p=0.84) | 3.1±4.5 (p=0.02) |
| horizontal component, mm | 1.0±4.0 (p=0.23) | 1.5±5.6 (p=0.39) | 0.5±2.4(p=0.40) |

#### Targeting Outcomes Following Technical Refinements

Before implementation of 2D assessment, the horizontal component of the marking error was −7.7 ± 4.3 mm (*P* <0.001), whereas the corresponding horizontal component of target adjustment was 6.7 ± 3.1 mm (*P* <0.001). Following implementation of 2D assessment, the horizontal component of the marking error was −0.5 ± 8.8 mm (*P* = 0.83). Nevertheless, the vertical component of the burr-hole placement error was 3.1 ± 4.5 mm (*P* = 0.02), demonstrating superior displacement. The exact-hit proportion increased numerically from 63.6% (7/11) before implementation of 2D assessment to 80.0% (12/15) thereafter, although the difference was not statistically significant (*P* = 0.407). No subsequent misses were documented following the initial bilateral case. Exact hits were documented in nine consecutive hematomas, from the 17th to the 25th. Following implementation of direct skull-surface marking, the mean burr-hole placement error decreased from 6.3 ± 4.0 mm (*n* = 21) to 2.7 ± 1.8 mm (*n* = 5).

#### Clinical Outcomes

No perioperative adverse events were documented. All 22 patients completed the 3-month clinical and radiological follow-up period. Recurrence necessitating reoperation was documented in 2 of 26 hematomas (7.7%), both occurring in the same patient with bilateral CSDH. The 3-month recurrence-free proportion was 92.3% (24/26) at the hematoma level and 95.5% (21/22) at the patient level. Both recurrent hematomas had been classified as exact hits during the initial surgery.

## 3. Discussion

M-MACS enabled direct MMA coagulation and severance through a single burr hole in 25 of 26 hematomas (96.2%), with exact hits achieved in 19 (73.1%), without dedicated intraoperative guidance systems. Marking CT enabled preoperative detection of positional discrepancies and target adjustment, while sequential technical modifications were associated with improved targeting performance. These findings support the technical feasibility of M-MACS but do not establish its efficacy in reducing CSDH recurrence.

### 3.1. Comparison with Existing MMA Localization Techniques

Reported approaches to MMA localization include anatomical landmarks, cerebral angiography, intraoperative fluoroscopy, neuronavigation, and CT-based reconstruction (3–6,10). Wessels et al. (10) reported a mean localization deviation of 4 mm using anatomical landmarks; however, this approach relies on average anatomical relationships rather than individualized MMA anatomy. Angiography, fluoroscopy, and neuronavigation enable patient-specific localization but require additional invasive procedures or specialized equipment.

Dowaki et al. (6) reported three-dimensional CT-guided burr-hole surgery incorporating MMA coagulation and severance (B-MACS), employing SYNAPSE VINCENT to delineate the MMA groove and anatomical landmarks to transfer the target onto the scalp. However, successful MMA capture was achieved in only 32 of 113 hematomas (28.3%), highlighting the need for further optimization.

M-MACS differs by incorporating marking CT to identify patient-specific positional discrepancies and adjust the intended burr-hole location before surgery. Although the MMA capture rate was 96.2%, direct comparisons with previous techniques are limited by variations in study populations, targeting methodologies, and outcome definitions. M-MACS also requires additional CT acquisition and image processing; its accuracy and efficiency relative to neuronavigation remain undetermined.

### 3.2. Technical Refinements and Targeting Accuracy

Accurate MMA-directed burr-hole positioning requires reproducible target transfer from imaging to the scalp and subsequently to the cranial surface.

The mean marking error was 8.3 ± 4.9 mm, with significant posterior displacement. This may reflect greater reliance on the more readily identifiable tragus than the lateral canthus, as well as geometric inaccuracies when linear measurements are transferred onto the curved scalp. Marking CT prompted a mean target adjustment of 6.1 ± 4.1 mm, with significant anterior displacement. Although this adjustment does not necessarily represent direct compensation for the initial marking error, it enables positional discrepancies to be identified and the target to be reassessed. All three mean positional distances were reduced following the implementation of 2D assessment.

The mean burr-hole placement error remained 5.6 ± 4.0 mm despite preoperative target modification. Soft-tissue thickness, nonparallel scalp and cranial surfaces, and tissue displacement during exposure and retraction may have contributed to this residual deviation. The skin incision was standardized at 2.5 cm to limit operative exposure. Subsequent direct cranial-surface marking was associated with a decrease in mean burr-hole placement error from 6.3 to 2.7 mm.

Although the mean burr-hole placement error approximated the trephine radius (5.75 mm), MMA capture was achieved in 96.2% of hematomas. The predominantly craniocaudal trajectory of the anterior MMA branch may facilitate successful capture despite displacement along its longitudinal axis. Thus, capture depends not only on positional deviation but also on the anatomical relationship between the burr hole and MMA trajectory.

Nine consecutive exact hits were documented from the 17th to the 25th hematoma. Nevertheless, the individual effects of technical modifications could not be separated from the learning curve. Further investigation employing a standardized technique is warranted.

### 3.3. Burr-Hole Site Selection and Feasibility of Hematoma Evacuation

M-MACS requires a balance between precise MMA localization and adequate hematoma evacuation. In the initial bilateral case, relatively inferior MMA targets complicated exposure because of temporal muscle thickness, and one burr hole was close to the hematoma margin. In the same patient, an intended burr-hole adjustment to avoid the superficial temporal artery was inadvertently reversed because of confusion regarding the contralateral side, resulting in the sole targeting miss in this series. Subsequently, targets were designated along the anterior MMA branch while avoiding excessively inferior locations and considering hematoma distribution. Independent head positioning was also adopted for each side in bilateral cases, after which no further misses occurred. Although all 26 hematomas were evacuated without additional or enlarged burr holes, this does not establish that all CSDHs can be adequately managed through a relatively inferior burr hole. Burr-hole selection should account for MMA anatomy and hematoma distribution, with adequate and safe evacuation taking priority over MMA targeting.

### 3.4. Clinical Outcomes and Recurrence

No perioperative adverse events were documented, and the 3-month recurrence-free proportion was 92.3% per hematoma. However, the absence of a control group precludes conclusions regarding the effectiveness of M-MACS in preventing recurrence.

Previous investigations have reported low recurrence rates following direct MMA coagulation during burr-hole evacuation for CSDH (3–6). Dowaki et al. (6) reported recurrence rates of 3.2% (1/31) after successful MMA capture and 15.8% (12/76) without capture (*P* = 0.103). Bootstrap logistic regression analysis identified successful B-MACS as a variable associated with reduced odds of recurrence (odds ratio, 0.36; 95% confidence interval, 0.19–0.78; *P* = 0.04).

In the present cohort, recurrence occurred in the 24th and 25th hematomas in the same patient with bilateral CSDH, despite angiographically verified occlusion of the targeted anterior MMA branches. Subsequent bilateral M-MACS targeting of the posterior convexity branches enabled their coagulation and severance, with angiographically verified vascular occlusion. Neither hematoma recurred during the subsequent observation period.

Additional treatment of the posterior convexity branches may have further reduced arterial perfusion to the outer hematoma membranes. However, its contribution cannot be distinguished from the effects of repeat evacuation or the natural clinical course. Although this observation suggests that M-MACS may be applicable beyond the anterior MMA branch, the optimal target branches and clinical benefits of additional MMA treatment remain uncertain.

### 3.5. Limitations

This study has several limitations. First, it was a retrospective, single-center case series with a small sample size. All preoperative image reconstructions, operative planning procedures, and postoperative evaluations were conducted by the first author, who participated in every surgical procedure, potentially introducing observer bias and limiting generalizability. Independent outcome assessment and interobserver reliability were not assessed.

Second, sequential technical modifications prevented the individual effects of each modification from being distinguished from the learning curve. Statistical analyses were exploratory and did not account for potential correlations between bilateral hematomas.

Third, the lack of a control group, limited cohort size, and 3-month follow-up precluded definitive assessment of procedural safety and clinical effectiveness. Because postoperative angiography was not routinely performed, successful MMA capture, coagulation, and severance did not necessarily establish complete vascular occlusion. The potential influence of postoperative Goreisan administration also could not be separated from that of M-MACS. Fourth, M-MACS necessitates supplementary CT acquisition and preoperative image processing. Radiation exposure, procedural efficiency, and cost-effectiveness relative to other localization modalities remain uninvestigated. Generalizability to image-processing platforms other than SYNAPSE VINCENT has not been established, and CT-derived measurements may differ from actual distances along the curved scalp surface.

Future prospective studies using standardized operative protocols, independent outcome assessment, larger cohorts, and extended follow-up are warranted. Comparative studies against conventional burr-hole surgery are needed to establish the additional clinical benefits of MMA coagulation and severance.

## 4. Conclusion

M-MACS facilitated individualized MMA localization and preoperative target modification using marking CT, achieving a 96.2% MMA capture rate without dedicated intraoperative guidance equipment. Sequential technical modifications were associated with improved targeting performance. Further prospective studies employing standardized techniques are warranted to establish its reproducibility, safety, and effectiveness in preventing CSDH recurrence.

## Data Availability

The data supporting the findings of this study are available from the corresponding author upon reasonable request, subject to institutional ethical requirements and patient privacy considerations.

## Acknowledgment None.

Conflicts of Interest

The authors declare that they have no conflicts of interest related to this study.

## References

1. Davies JM, Knopman J, Mokin M, et al. Adjunctive middle meningeal artery embolization for subdural hematoma. N Engl J Med. 2024;391(20):1890–900. doi: 10.1056/NEJMoa2313472

2. Fiorella D, Monteith SJ, Hanel R, et al. Embolization of the middle meningeal artery for chronic subdural hematoma. N Engl J Med. 2025;392(9):855–64. doi: 10.1056/nejmoa2409845

3. Cardoso ER. Single pterional bur hole coupled with coagulation of the middle meningeal artery for management of a chronic subdural hematoma in a 98-year-old patient: illustrative case. Am J Case Rep. 2023;24:e940045. doi: 10.12659/AJCR.940045.

4. Cardoso ER, Abbas R, Stone EM, et al. Combined pterional burr hole and coagulation of middle meningeal artery for chronic subdural hematoma. Surg Neurol Int. 2024;15:254. doi: 10.25259/SNI_180_2024.

5. Sun T, Shao D, Li J, et al. Therapeutic efficacy of drilling drainage combined with intraoperative middle meningeal artery occlusion in the management of chronic subdural hematoma: a clinical study. Neurosurg Rev. 2024;47(1):293. doi: 10.1007/s10143-024-02501-1.

6. Dowaki R, Fukuda S, Taniguchi H, et al. Three-dimensional computed tomography-guided burr-hole surgery with middle meningeal artery coagulation and severance (B-MACS) for chronic subdural hematoma: a retrospective clinical study. Neurosurg Rev. 2026;49(1):336. doi: 10.1007/s10143-026-04265-2

7. Fujisawa N, Oya S, Yoshida S, et al. A prospective randomized study on the preventive effect of Japanese herbal Kampo medicine Goreisan for recurrence of chronic subdural hematoma. Neurol Med Chir (Tokyo). 2021;61(1):12–20. doi: 10.2176/nmc.oa.2020-0287.

8. Katayama K, Matsuda N, Kakuta K, et al. The effect of Goreisan on the prevention of chronic subdural hematoma recurrence: multi-center randomized controlled study. J Neurotrauma. 2018;35(13):1537–42. doi: 10.1089/neu.2017.5407.

9. Kanda Y. Investigation of the freely available easy-to-use software ‘EZR’ for medical statistics. Bone Marrow Transplant. 2013;48(3):452–8. doi: 10.1038/bmt.2012.244

10. Wessels L, Brunk I, Rusakowa E, et al. Template-based target point localization for occlusion of the middle meningeal artery during evacuation of space-occupying chronic subdural hematoma. J Neurosurg. 2024;140(6):1683–9. doi: 10.3171/2023.11.jns231698

